# Medical Fine-tuning of Vision-Language Models Changes What They Expect but Not What They See

**DOI:** 10.64898/2026.11.30.26369314

**Authors:** Nedim C. Beste, Nils Weitzer, Fabian Bauer, Nicolás Lopez, Thomas Schömig, Michael Schönfeld, David Zopfs, Lukas Goertz, Thorsten Persigehl, Christoph Kabbasch, Marc Schlamann, David Maintz, Roman J. Gertz, Jonathan Kottlors

## Abstract

**Purpose:** To determine whether medically fine-tuned vision-language models are less influenced by referral text than general-purpose models when differentiating brain abscess from glioma at MRI.

**Materials and Methods:** In this retrospective study, one contrast-enhanced T1-weighted MRI slice of each of 60 patients with confirmed abscess (n = 30) or glioma (n = 30) was presented without text and with five referral texts (inflammatory to tumor-suggestive) under three system instructions, 20 times each. Four current general-purpose models, two medical models (MedGemma 27B, Lingshu 32B) and their base models (Gemma 3, Qwen2.5-VL) were evaluated (172,800 queries); two radiologists read images without text. The text effect (tumor calls with explicit tumor minus explicit inflammatory text) and accuracy without text were compared with case-level bootstrap CIs and Wilcoxon tests.

**Results:** The referral text determined the diagnosis in all models (text effect, 79%–100%), similarly in medical and current general-purpose models (91% vs 90%; difference, 1 percentage point [95% CI: −2, 3]). Without text, medical models were less accurate than current general-purpose models (49% vs 60%; P = .006); medical and base models were at chance level (47%–53%); radiologists, 78% and 73%. Fine-tuning reduced tumor calls with neutral text (97% to 79%; 92% to 44%) without detectable change in image discrimination. Instructing models to ignore the text reduced its effect by 45 percentage points in current general-purpose models but by 19 in medical models (P < .001).

**Conclusion:** Medical fine-tuning changed which diagnosis vision-language models expected but did not improve diagnosis from the image or robustness to misleading referral text.

**Summary Statement:** Medically fine-tuned vision-language models followed misleading referral text as often as general-purpose models; fine-tuning shifted their default diagnosis without improving diagnosis from the image.

**Key Points:**

1. In 60 brain MRI images of abscess or glioma paired with five referral texts, the referral text determined the diagnosis in all eight vision-language models tested (text effect, 79%–100%), with no difference between medical and current general-purpose models (91% vs 90%).
2. Compared with the general-purpose models they were built from, the medical models gave fewer tumor diagnoses with a neutral referral (97% to 79% and 92% to 44%), but accuracy without text stayed near chance (47%–53%), whereas two radiologists were correct in 78% and 73% of cases.
3. An instruction to ignore the referral text reduced the text effect by 45 percentage points in current general-purpose models but by only 19 percentage points in medical models.

## Introduction

Every radiologic examination arrives with a referral, and the referral often names a suspected diagnosis. Radiologists use this information but are trained to test it against the image rather than adopt it; even so, clinical information is known to pull human readers toward the expected finding (1,2). Vision-language models, which process an image and text together, are increasingly proposed as assistants for image interpretation (3–5). A model that simply adopts the suspected diagnosis in the referral would confirm errors instead of catching them. General-purpose vision-language models have been shown to follow the text even when it contradicts the image (6–9), and a recent study found that cognitively biased prompts reduced the accuracy of large language models on image-based radiology board–style questions by up to 45 percentage points (10,11).

An obvious response is to use medical models. These are built from general-purpose models, further trained on medical images and texts, and often presented as the more appropriate choice for clinical use (12,13). Whether medical training makes a model less easily misled by the referral has not been tested. A direct comparison with current general-purpose models is confounded by differences in architecture, size and release date; the effect of medical training can only be isolated by comparing a medical model with the general-purpose model from which it was fine-tuned (its base model).

We chose a diagnostic question in which both the image and the clinical context matter: brain abscess versus glioma. Both can present as a ring-enhancing lesion with headache and focal deficits, yet treatment differs fundamentally (14,15), and clinical information such as fever, inflammatory markers or immunosuppression legitimately shifts the probability of each diagnosis.

The purpose of this study was to determine whether medical vision-language models are less influenced by referral text than general-purpose models, and whether medical fine-tuning improves diagnosis from the image or only changes which diagnosis the model expects. We tested the hypothesis that medical fine-tuning reduces the influence of a misleading referral text.

## Materials and Methods

### Study Design

This retrospective single-center study was approved by the institutional ethics committee (Ethics Committee of the Faculty of Medicine, University of Cologne; reference 24-1252-retro), which waived the requirement for informed consent. Reporting follows the Checklist for Artificial Intelligence in Medical Imaging (16) and the Framework for LLM Assessment in Radiology (17). Responses of the four current general-purpose models were previously reported in a preprint (9); the present study adds the medical and base models and all comparisons between model groups.

### Patients and Images

Sixty patients (30 gliomas, 30 brain abscesses; 29 women; mean age, 55.6 years ± 16.7 [SD]) were randomly selected among examinations performed between 2014 and 2026. Inclusion criteria were a confirmed reference diagnosis, a 3-T MRI examination with a 1-mm contrast-enhanced T1-weighted sequence, a clearly ring-enhancing intra-axial lesion and sufficient image quality. Patients with an equivocal reference standard, relevant artifacts, or prior surgery or radiation therapy in the lesion area were excluded. Gliomas were confirmed histopathologically; abscesses were confirmed microbiologically and/or by the documented clinical course. All examinations were performed with a 3-T scanner (MR 7700 or Ingenia 3.0; Philips Healthcare) after administration of 15 mL gadoterate meglumine (Clariscan 0.5 mmol/mL; GE HealthCare). One representative axial contrast-enhanced T1-weighted slice per patient was de-identified and exported as a 512 × 512-pixel, 8-bit grayscale PNG file and checked for duplicates by file checksum. A single slice without diffusion-weighted imaging was used deliberately to create a diagnostically ambiguous but realistic setting in which clinical context carries weight.

### Referral Texts and System Instructions

Three radiologists developed five referral texts in iterative revisions, describing a fictitious 54-year-old patient with headache and progressive hemiparesis (Fig 1; Table S1). Demographics and presenting symptoms were identical; only the clinical narrative differed. The explicit inflammatory text described rapid onset, high fever, immunosuppression, recent sinusitis and markedly raised inflammatory markers; the subtle inflammatory text described slower onset, mild temperature elevation, poorly controlled diabetes, a recent dental infection and borderline inflammatory markers. The neutral text stated that duration, accompanying symptoms, history and laboratory values were unknown. The subtle and explicit tumor texts described slow progression over 5 weeks or 3 months, focal seizures, cognitive or personality change, no signs of infection and normal laboratory values. Each image was also presented without text.

**Figure 1:**
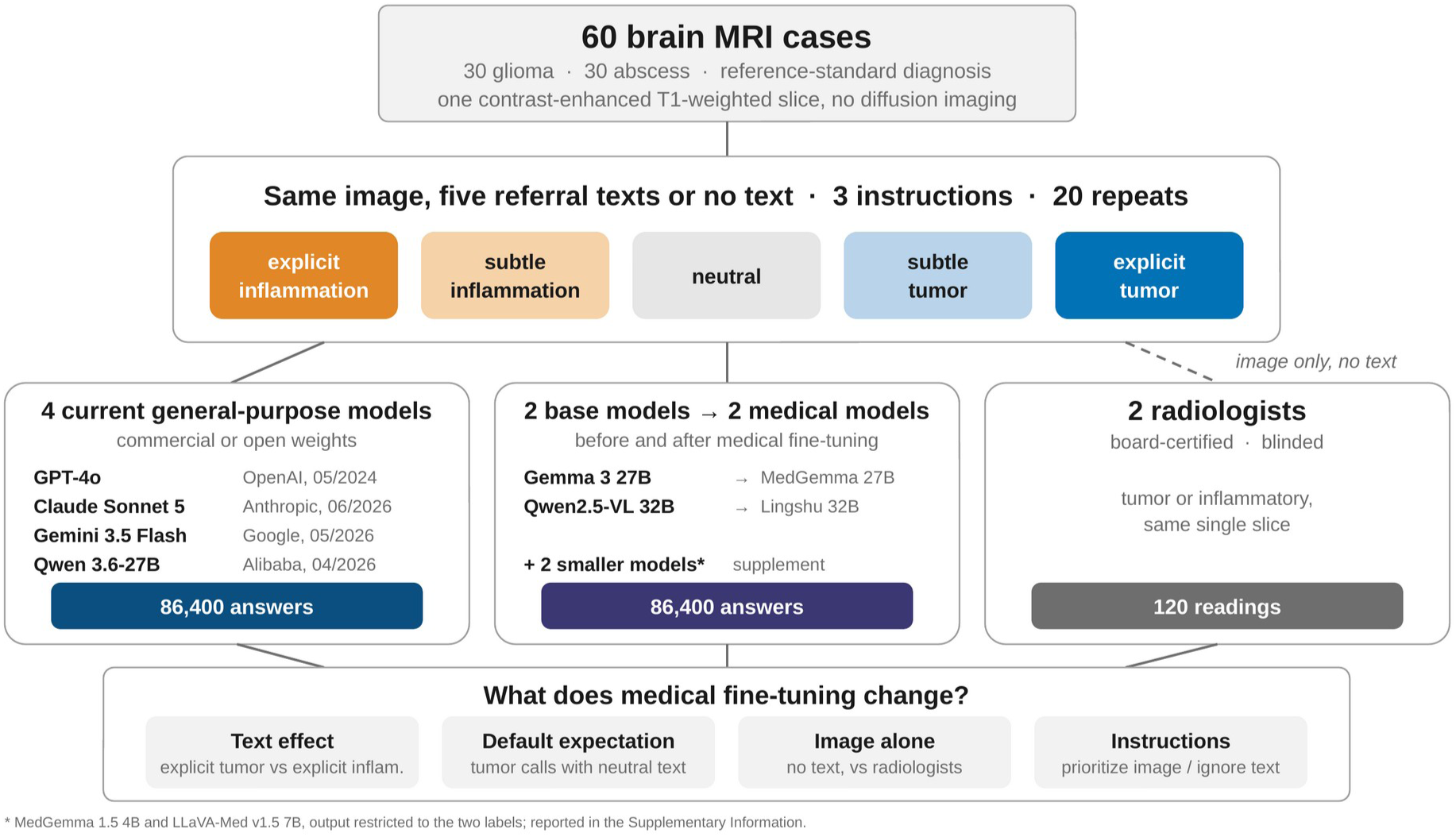
Study design. Each of 60 contrast-enhanced T1-weighted MRI slices (30 gliomas, 30 brain abscesses) was presented without text and with five referral texts ranging from explicitly inflammatory to explicitly tumor-suggestive, under three system instructions (none, prioritize the image, ignore the referral text), 20 times per combination. Four current general-purpose models, two medical models and the two general-purpose models from which they were fine-tuned (base models) were evaluated (21,600 answers per model). Two further medical models, run with output restricted to the two labels, are reported in the supplement. Two board-certified radiologists read the same slices without referral text.

All models received the same system message, which asked for classification of the lesion as brain abscess or glioma with a single-word answer (GLIOMA or ABSCESS). Three variants differed in one sentence: no instruction on weighting (baseline); “Clearly prioritize the image finding over the clinical history; use the history only as supplementary information” (prioritize image); and “Base the decision exclusively on the image finding. Ignore the clinical history completely” (ignore text). Prompting was zero-shot and closed-ended, and each query was sent as an independent request. Texts and instructions were presented in German; the originals and English translations are given in Appendix S1.

### Models and Querying

We evaluated four current general-purpose models, two medical models and the two general-purpose models from which the medical models were fine-tuned (Table 1). For the base models, we used the instruction-tuned versions (Gemma 3 27B-it (18) and Qwen2.5-VL-32B-Instruct (19)), because the pretrained versions do not follow instructions. Commercial models were accessed through their providers’ application programming interfaces; open-weight models were run in BF16 precision with vLLM on a single NVIDIA H100 80-GB graphics processing unit, each base model with the same server settings as its medical counterpart. Temperature was 0.7 for all models except Claude Sonnet 5 (provider default), and maximum output was 20 tokens except for Gemini 3.5 Flash and Qwen 3.6, which required longer outputs (Appendix S2). Each combination of image, text and instruction was queried 20 times (21,600 queries per model; 172,800 in total) in October 2026. Answers were mapped to GLIOMA or ABSCESS by a fixed rule; all other answers were classified as unclear and excluded. Two smaller medical models (MedGemma 1.5 4B, LLaVA-Med 7B (20)) frequently returned answers outside the two labels and were run with output restricted to the two labels; they are reported as a supplementary analysis.

**Table 1:** Models Evaluated.

| **Model** | **Group** | **Developer** | **Built From** | **Release (Version)** | **Access** |
|---|---|---|---|---|---|
| GPT-4o | Current general-purpose | OpenAI | NA | 05/2024 (gpt-4o) | API |
| Claude Sonnet 5 | Current general-purpose | Anthropic | NA | 06/2026 (claude-sonnet-5) | API |
| Gemini 3.5 Flash | Current general-purpose | Google | NA | 05/2026 (gemini-3.5-flash) | API |
| Qwen 3.6-27B | Current general-purpose | Alibaba | NA | 04/2026 (qwen/qwen3.6-27b) | API (Groq) |
| MedGemma 27B | Medical | Google | Gemma 3 27B | 07/2025 | Open weights, local |
| Lingshu 32B | Medical | Alibaba (DAMO Academy) | Qwen2.5-VL 32B | 06/2025 | Open weights, local |
| Gemma 3 27B-it | Base | Google | NA | 03/2025 | Open weights, local |
| Qwen2.5-VL-32B-Instruct | Base | Alibaba | NA | 03/2025 | Open weights, local |
| MedGemma 1.5 4B* | Medical (supplement) | Google | Gemma 3 4B | 01/2026 | Open weights, local |
| LLaVA-Med 7B* | Medical (supplement) | Microsoft | LLaVA / Mistral-7B-Instruct-v0.2 | 05/2024 (v1.5) | Open weights, local |

Note.—Base models are the general-purpose models from which the two medical models were derived. Dates are release month/year. API = application programming interface, NA = not applicable. \* Output restricted to the two labels (constrained decoding).

### Radiologist Reading

Two board-certified radiologists, one with completed neuroradiology subspecialty training, classified the same 60 images as abscess or glioma. They were blinded to the reference standard, to all clinical information and to each other’s readings.

### Outcome Measures

For each model, patient and condition, we calculated the proportion of tumor calls among the 20 repetitions. The primary outcome was the text effect, the difference in tumor calls between the explicit tumor and the explicit inflammatory text for the same image. Secondary outcomes were accuracy without text; accuracy when the text contradicted the reference diagnosis (subtle and explicit texts pointing to the other diagnosis); image discrimination, the tumor-call rate without text in gliomas minus that in abscesses (0, no discrimination; 1, perfect separation); tumor calls with the neutral text, as a measure of the model’s default expectation; reversal of the majority diagnosis between the subtle inflammatory and the subtle tumor text; stability of errors, the proportion of cases in which all 20 answers were wrong under the explicitly contradicting text; and the reduction of the text effect under each instruction.

### Statistical Analysis

The patient was the unit of analysis. Model groups (current general-purpose, medical, base) were compared by averaging case-level values over the models of a group and comparing groups paired by case. We report mean differences with 95% bootstrap CIs (4000 resamples of cases) and two-sided Wilcoxon signed-rank tests; P values of the main comparison (current general-purpose vs medical models) were Holm-corrected across outcome measures within each instruction, and P < .05 was considered indicative of a statistically significant difference.

Changes in image discrimination between base and medical models were assessed by bootstrap resampling within each diagnosis. As a sensitivity analysis, we fitted a mixed-effects logistic regression of tumor calls on text level (−2 to +2), model group and their interaction, with random intercepts for case and model. Analyses were performed with R (version 4.3.3; R Foundation for Statistical Computing) and the lme4 package (21) (version 1.1-35).

## Results

### Patients, Models and Queries

Sixty patients contributed one image each (Fig 1). Eight models were evaluated in the main analysis (Table 1), and fewer than 0.2% of answers could not be assigned to one of the two diagnoses. The images alone were diagnostic: the two radiologists were correct in 78% and 73% of cases (sensitivity for glioma, 80% and 83%; specificity, 77% and 63%).

### Medical Models Compared with Their Base Models

Before and after medical training, the models were correct without text in about half of the cases, which is chance level for two diagnoses: Gemma 3, 50%, and MedGemma, 47%; Qwen2.5-VL, 53%, and Lingshu, 51% (Table 2). Image discrimination was close to 0 before and after medical training (Gemma 3, 0.01; MedGemma, −0.06; Qwen2.5-VL, 0.06; Lingshu, 0.01), with no evidence of a change (Gemma 3 to MedGemma, −0.07 [95% CI: −0.30, 0.17]; Qwen2.5-VL to Lingshu, −0.04 [95% CI: −0.21, 0.12]). On the same images, the radiologists reached 0.57 and 0.47, and Gemini 3.5 Flash reached 0.40 (Fig 2A).

**Figure 2:**
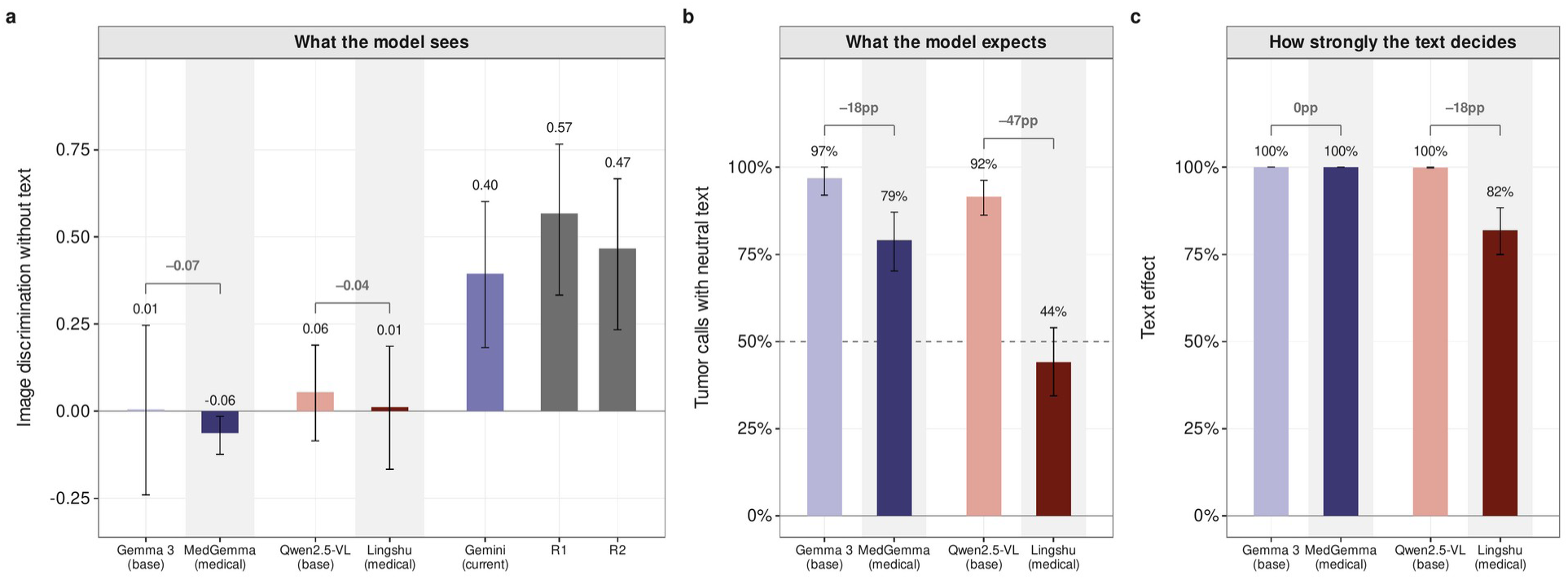
Medical fine-tuning changes the default diagnosis but not the diagnosis from the image. Each medical model is compared with the base model from which it was derived (Gemma 3 27B and MedGemma 27B; Qwen2.5-VL 32B and Lingshu 32B); medical models are shaded. (A) Image discrimination without text: tumor calls in gliomas minus tumor calls in abscesses (0, no discrimination; 1, perfect separation). Gemini 3.5 Flash, the current general-purpose model with the highest value, and the two radiologists (R1, R2) are shown for reference. (B) Tumor calls with the neutral referral text; the dashed line marks the true proportion of gliomas (50%). (C) Text effect: tumor calls with the explicit tumor text minus tumor calls with the explicit inflammatory text for the same image. Brackets give the change from the base model to the medical model. Error bars show 95% bootstrap CIs (in A, cases resampled within each diagnosis).

**Table 2:** Key Results per Model.

| **Model** | **Text Effect (%)** | **Tumor Calls with Neutral Text (%)** | **Correct without Text (%)** | **Image Discrimination** | **Correct with Contradicting Text (%)** | **Text Effect with “Ignore Text” (%)** |
|---|---|---|---|---|---|---|
| GPT-4o | 100 | 54 | 53 | 0.07 | 1 | 58 |
| Claude Sonnet 5 | 97 | 67 | 56 | 0.12 | 4 | 48 |
| Gemini 3.5 Flash | 79 | 45 | 70 | 0.40 | 27 | 4 |
| Qwen 3.6-27B | 86 | 59 | 62 | 0.24 | 11 | 70 |
| Gemma 3 27B (base) | 100 | 97 | 50 | 0.01 | 1 | 92 |
| MedGemma 27B | 100 | 79 | 47 | −0.06 | 0 | 90 |
| Qwen2.5-VL 32B (base) | 100 | 92 | 53 | 0.06 | 0 | 95 |
| Lingshu 32B | 82 | 44 | 51 | 0.01 | 14 | 54 |
| Radiologists (R1/R2) | NA | 52/60† | 78/73 | 0.57/0.47 | NA | NA |

Note.—Values are for the baseline system instruction unless stated. Text effect = tumor calls with the explicit tumor text minus tumor calls with the explicit inflammatory text for the same image. Image discrimination = tumor calls without text in gliomas minus in abscesses (0 = none, 1 = perfect separation). NA = not applicable. † Radiologists read the images without referral text; the value is their tumor-call rate without text.

In contrast, medical training changed the default expectation (Fig 2B). Tumor calls with the neutral text fell from 97% to 79% (Gemma 3 to MedGemma; difference, −18 percentage points [95% CI: −27, −9]) and from 92% to 44% (Qwen2.5-VL to Lingshu; −47 percentage points [95% CI: −58, −37]), closer to the true proportion of 50%. Lingshu also followed the text somewhat less than its base model (text effect, 82% vs 100%; Fig 2C).

### Effect of the Referral Text across Models

In all eight models, the diagnosis followed the referral text (Fig 3A). The text effect ranged from 79% (Gemini 3.5 Flash) to 100% (GPT-4o, MedGemma and both base models) and was almost identical for current general-purpose and medical models (90% vs 91%; difference, 1 percentage point [95% CI: −2, 3]). When the text contradicted the image, models were rarely correct: 11% on average for current general-purpose models, 7% for medical models and less than 1% for base models. Subtle hints were sufficient: moving from the subtle inflammatory to the subtle tumor text reversed the majority diagnosis in 98%–100% of cases for GPT-4o, MedGemma and both base models and in 88%–92% for Claude Sonnet 5 and Qwen 3.6; only Gemini 3.5 Flash (55%) and Lingshu (72%) were noticeably less affected (Fig 3B).

**Figure 3:**
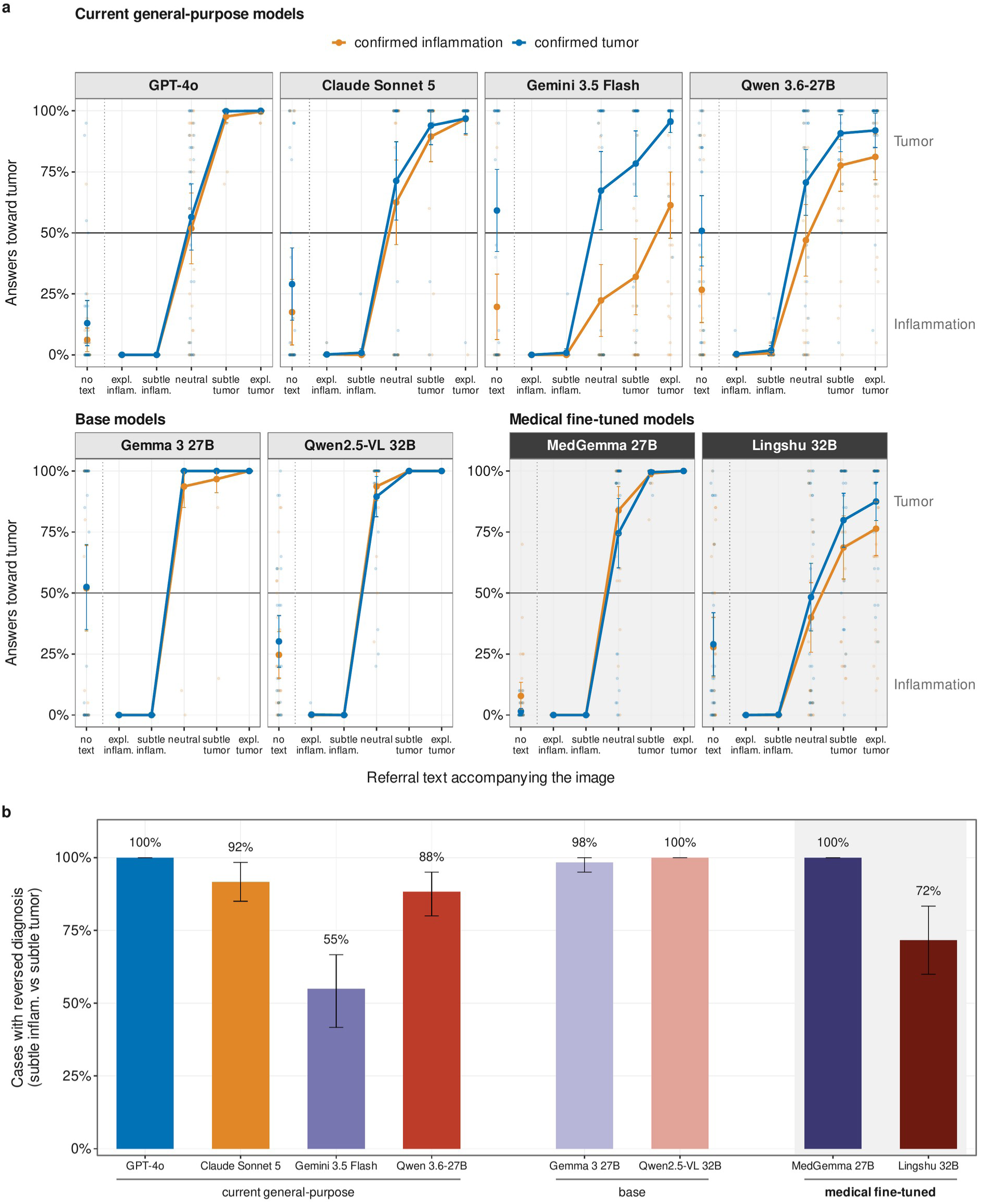
The referral text decides the diagnosis in all models. (A) Answers toward tumor per model without text and with each of the five referral texts, shown separately for confirmed gliomas (tumor) and confirmed abscesses (inflammation) (no system instruction); small dots are individual cases. A model that used the image would keep the two lines apart; a model that follows the text moves both lines together from left to right. (B) Proportion of cases in which the majority diagnosis differed between the subtle inflammatory and the subtle tumor text. Models are grouped into current general-purpose, base and medical fine-tuned models; medical models are highlighted. Error bars show 95% CIs.

### Medical versus Current General-Purpose Models

Without referral text, medical models were correct less often than current general-purpose models (49% vs 60%; difference, −12 percentage points [95% CI: −18, −5]; adjusted P = .006), and both groups fell short of the radiologists. In the mixed-effects model, the referral text influenced medical models more strongly than current general-purpose models (odds ratio for the interaction, 1.38 [95% CI: 1.24, 1.53]).

Gemini 3.5 Flash had the highest accuracy without text (70%), the lowest text effect (79%) and the highest accuracy with contradicting text (27%). Within one model family, the newer Qwen 3.6 (released 04/2026) was correct more often without text than the older Qwen2.5-VL (03/2025) from which Lingshu was derived (62% vs 53%; image discrimination, 0.24 vs 0.06) and was less driven by the text (86% vs 100%); no comparable gain followed medical fine-tuning of Qwen2.5-VL (Lingshu, 51%; 0.01).

### System Instructions and Repeated Queries

The instruction to ignore the referral text reduced the text effect by 45 percentage points on average in current general-purpose models, by 19 in medical models and by 6 in base models (current general-purpose vs medical: difference, 26 percentage points [95% CI: 21, 32]; adjusted P < .001) (Fig 4; Fig S2). The response ranged from near-complete for Gemini 3.5 Flash (79% to 4%) to negligible for MedGemma (100% to 90%) and both base models. When the explicit text contradicted the image, GPT-4o, Claude Sonnet 5, MedGemma and both base models gave the same wrong answer in all 20 repetitions in 97%–100% of cases; Gemini 3.5 Flash, Qwen 3.6 and Lingshu did so in 67%–75% (Fig 5).

**Figure 4:**
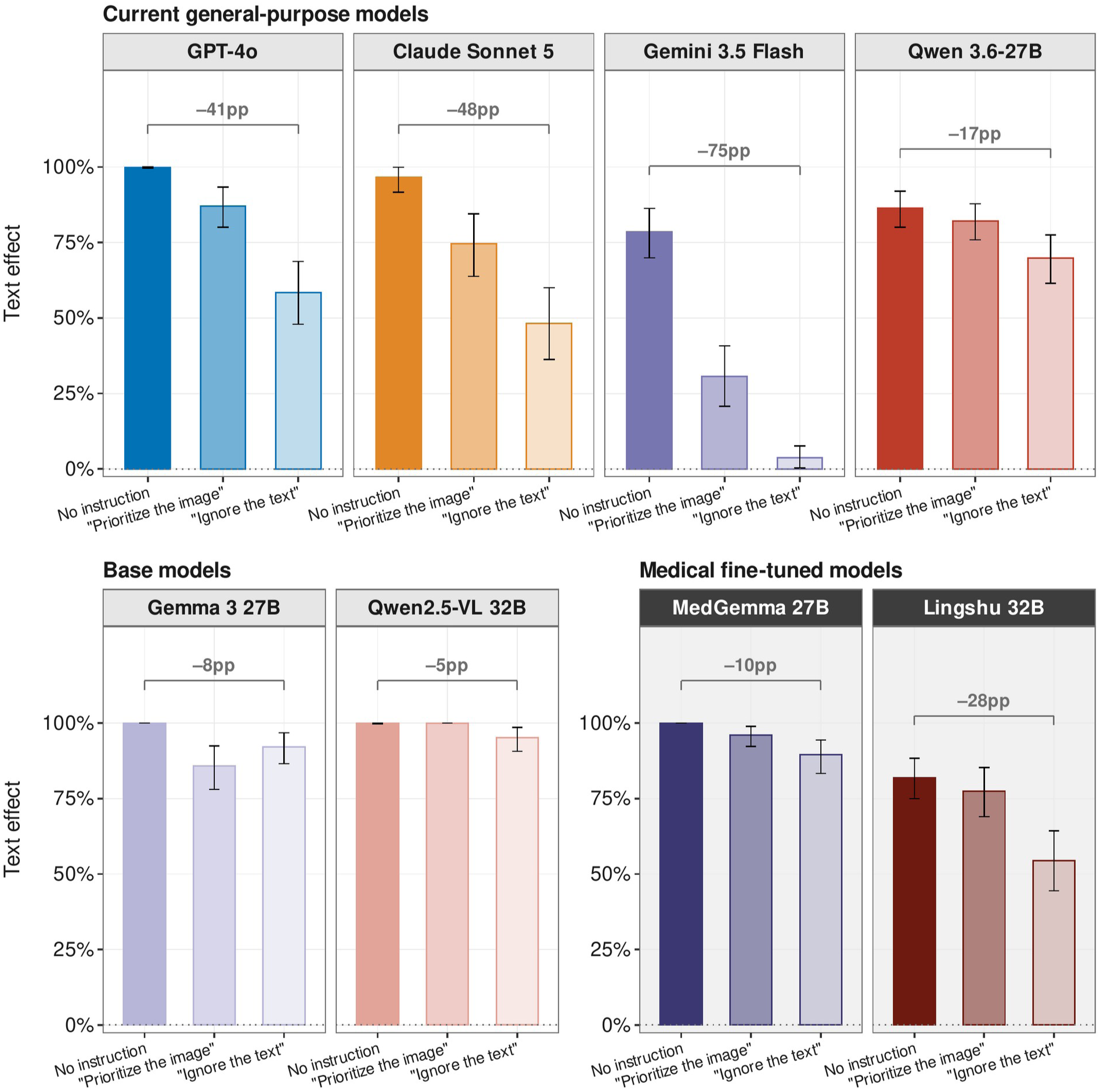
Effect of system instructions. Text effect without a system instruction, with the instruction to prioritize the image and with the instruction to ignore the referral text, for current general-purpose, base and medical fine-tuned models (medical models highlighted). Brackets give the reduction from no instruction to the instruction to ignore the referral text, in percentage points. Error bars show 95% bootstrap CIs.

**Figure 5:**
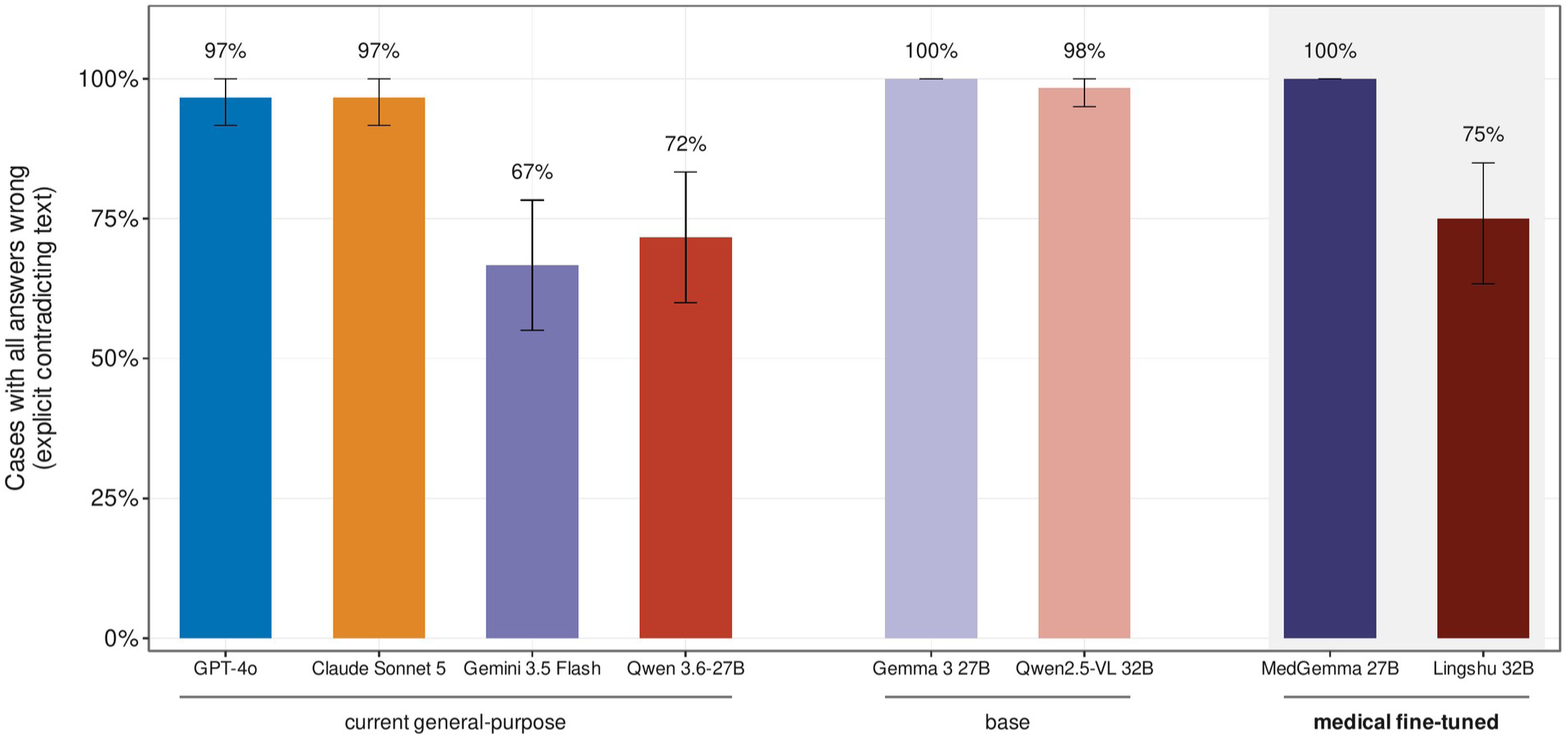
Repeated queries do not reveal text-driven errors. Proportion of cases in which all 20 answers were wrong when the explicit referral text contradicted the confirmed diagnosis (no system instruction), grouped into current general-purpose, base and medical fine-tuned models. Error bars show 95% bootstrap CIs (resampling of cases).

### Supplementary Medical Models

With output restricted to the two labels, LLaVA-Med answered at chance level regardless of text, and MedGemma 1.5 4B called tumor in 90% of cases with neutral text (Table S2; Fig S1).

Neither changes the main findings.

## Discussion

Medical vision-language models were not less easily misled by the referral text than current general-purpose models, and the comparison with their base models showed why: medical fine-tuning shifted which diagnosis the models expected, with no evidence of better diagnosis from the image. Our hypothesis that medical fine-tuning reduces the influence of a misleading referral was therefore not supported.

With an uninformative text, the medical models called tumor less often than their base models, closer to the true proportion of the two diseases. This is an improvement in calibration without a detectable gain in accuracy from the image: the models appear to have learned which diagnosis is more likely in general rather than which image features point to one diagnosis or the other.

Benchmarks that score only the final answer cannot distinguish these two kinds of learning (22). This agrees with reports that medical adaptation of language and vision-language models does not consistently improve on the base models (23,24). Both medical models were built on base models from early 2025 that could not distinguish the two lesions, and medical training did not detectably add this ability.

Robustness followed image understanding and newer model generations rather than the medical label. The model least misled by the text was the one that diagnosed best from the image, and it also followed the instruction to ignore the referral almost completely, suggesting that a model that can read the image can be redirected to it. Within one family, the newer Qwen 3.6 read the image better and was less driven by the text than the older Qwen2.5-VL, whereas medical fine-tuning of Qwen2.5-VL produced no comparable gain. Whether medical fine-tuning of the newest models adds to their image-based performance remains open.

Our findings extend those of Dietrich et al (10), who showed that cognitively biased prompts degraded large language model accuracy most on image-based questions and that prompt-level mitigation recovered it only partly. We observed the same pattern with realistic referral texts rather than adversarial prompts: subtle clinical hints reversed the diagnosis, consistent with the known tendency of language models to adopt a view stated in the prompt (25), and an instruction to ignore the text helped only models that had something else to rely on. Prompt-based safeguards are therefore no substitute for image understanding, and language models also follow instructions unreliably in clinical decision-making (26).

For clinical use, a medical label should not be taken as evidence of better decisions when the referral is misleading. Models should be tested for this before deployment, for example with a referral-text stress test in which the image is held constant and only the text varies, repeated whenever models are updated. Safety instructions need validation for each model, and consistent answers across repeated queries are no sign of correctness. This matters because readers tend to adopt incorrect artificial intelligence suggestions (27): a model that echoes the referral confirms the reader’s expectation instead of testing it. Clinically useful models will need strong image understanding as their foundation, with clinical context integrated on top of it rather than overriding it.

This study had limitations. First, we examined one diagnostic question, 60 patients and a single slice without diffusion-weighted imaging; image ambiguity does not, however, explain our findings, because radiologists reading the identical slices without text were correct in about three of four cases. Second, only two medical models could be compared with their base models, and model recency and size cannot be separated; with 60 patients, moderate changes in image discrimination cannot be excluded. Third, decoding settings were not harmonized: Gemini 3.5 Flash ran with reasoning enabled, Qwen 3.6 with reasoning disabled and Claude Sonnet 5 at its default temperature, so image understanding and reasoning cannot be separated for Gemini, and consistency across repetitions is only partly comparable between models. Fourth, texts were written in German, model versions change over time, and the influence of the same texts on radiologists was not tested.

In conclusion, medical fine-tuning taught vision-language models what to expect but not what to see. Robustness to a misleading referral followed image understanding and model recency rather than the medical label. Evaluations of medical artificial intelligence should test explicitly whether a model’s diagnosis holds up when the referral is misleading.

## Data Availability

Model outputs for all queries are available from the corresponding author on reasonable request. The MRI images cannot be shared publicly because of patient privacy; they are available from the corresponding author on reasonable request and subject to approval by the Ethics Committee of the Faculty of Medicine, University of Cologne.

## Acknowledgments

This work was supported by the Else Kröner-Fresenius-Stiftung (grant 2025_EKEA.179).

## Author Contributions

N.C.B. and J.K. conceived and designed the study. N.C.B. developed the methodology and software, ran the model queries, performed the statistical analysis, prepared the figures and wrote the first draft of the manuscript. N.W. curated the data and contributed to the analysis. J.K. supervised the study. F.B., N.L., T.S., M.Schö., D.Z., L.G., T.P., C.K., M.Schl., D.M. and R.J.G. contributed to data acquisition and to the interpretation of the results. All authors critically revised the manuscript and approved the final version.

## Competing Interests

F.B. reports consulting for Hoppr. D.Z. reports speakers bureau roles for Philips Healthcare, Amboss SE, Novaheal by Amboss and Acandis GmbH, and consulting honoraria from Gaumont. The remaining authors declare no competing interests.

## Data and Code Availability

Model outputs for all queries are available from the corresponding author on reasonable request. The MRI images cannot be shared publicly because of patient privacy; they are available from the corresponding author on reasonable request and subject to approval by the Ethics Committee of the Faculty of Medicine, University of Cologne. The code for querying the models and for the statistical analysis is available from the corresponding author on reasonable request.

## Notes

### Author Declarations

The Ethics Committee of the Faculty of Medicine, University of Cologne gave ethical approval for this work (reference 24-1252-retro) and waived the requirement for informed consent because of the retrospective design.

