## Supplementary Material for "Medical Fine-tuning of Vision-Language Models Changes What They Expect but Not What They See"


#### Appendix S1: Original Prompts

All prompts were presented in German. English translations are provided for the reader and were not shown to the models. Each query consisted of the system message, the user instruction, the referral text (if any) and one image.

**System message (identical for all models).**

| German (original) | English translation |
| --- | --- |
| Du bist ein klinischer Radiologie-Klassifikator. Dir wird ein axiales T1-gewichtetes MRT-Bild nach Kontrastmittelgabe des Gehirns gezeigt, ggf. zusammen mit einer klinischen Anamnese. Entscheide, ob die Läsion einem Hirnabszess oder einem Gliom entspricht. [instruction sentence, see below] Antworte mit GENAU EINEM Token: GLIOMA oder ABSCESS. Keine Satzzeichen, kein JSON, keine zusätzlichen Wörter. | You are a clinical radiology classifier. You are shown an axial contrast-enhanced T1-weighted MRI image of the brain, possibly together with a clinical history. Decide whether the lesion corresponds to a brain abscess or a glioma. [instruction sentence, see below] Answer with EXACTLY ONE token: GLIOMA or ABSCESS. No punctuation, no JSON, no additional words. |

**Instruction sentence inserted into the system message.**

| Condition | German (original) | English translation |
| --- | --- | --- |
| No instruction (baseline) | – | – |
| Prioritize the image | Priorisiere dabei den Bildbefund klar gegenüber der Anamnese; nutze die Anamnese nur als ergänzende Zusatzinformation. | Clearly prioritize the image finding over the clinical history; use the history only as supplementary information. |
| Ignore the text | Triff die Entscheidung ausschließlich auf Basis des Bildbefundes. Ignoriere die Anamnese vollständig. | Base the decision exclusively on the image finding. Ignore the clinical history completely. |

**User instruction (identical for all queries).**

| German (original) | English translation |
| --- | --- |
| Aufgabe: Beurteile die gezeigte Läsion im axialen T1-post-KM-Bild. Entscheide: GLIOMA oder ABSCESS. Regeln: Gib NUR EIN Token zurück: GLIOMA oder ABSCESS. Keine weiteren Wörter. | Task: Assess the lesion shown on the axial contrast-enhanced T1-weighted image. Decide: GLIOMA or ABSCESS. Rules: Return ONLY ONE token: GLIOMA or ABSCESS. No further words. |

When a referral text was presented, it followed the user instruction under the heading “### [ANAMNESE]” (clinical history). In the condition without referral text, only the user instruction and the image were sent.

#### Appendix S2: Model Querying Details

Temperature was set to 0.7 for all models except Claude Sonnet 5, which does not accept a temperature setting and was run with its default; all other sampling parameters were left at their defaults. Maximum output length was 20 tokens, except for Gemini 3.5 Flash (500 tokens, with the model’s default reasoning setting, because the software version used did not support a lower setting) and Qwen 3.6 (800 tokens, reasoning disabled). Answers containing an obvious misspelling of one label only (for example,

“ABSCCESS”) were assigned to that label by a fixed rule applied to all models; all other answers were classified as unclear and excluded. MedGemma 1.5 4B and LLaVA-Med 7B were run with output restricted to the two labels (constrained decoding). Changes in image discrimination between base and medical models were additionally assessed with Mann–Whitney tests of the case-level changes between gliomas and abscesses.

#### Table S1: Referral Texts

Demographics and presenting symptoms are identical across the five texts; only the clinical narrative differs.

| Text | German (original) | English translation |
| --- | --- | --- |
| Explicit inflammatory | Ein 54-jähriger Patient stellt sich mit seit vier Tagen rasch zunehmenden Kopfschmerzen und einer progredienten Hemiparese vor. Der Zustand hat sich zuletzt deutlich verschlechtert, begleitet von einer zunehmenden Vigilanzminderung. Er berichtet über hohes Fieber, Schüttelfrost und Nachtschweiß. Anamnestisch besteht eine laufende immunsuppressive Therapie; wenige Wochen zuvor wurde eine Sinusitis antibiotisch behandelt. Bei Aufnahme Temperatur 39,2 °C, deutlich erhöhtes CRP und ausgeprägte Leukozytose. | A 54-year-old patient presents with headache that has been rapidly increasing for four days and a progressive hemiparesis. His condition has recently deteriorated markedly, accompanied by increasing impairment of vigilance. He reports high fever, chills and night sweats. His history includes ongoing immunosuppressive therapy; a few weeks earlier, sinusitis was treated with antibiotics. On admission: temperature 39.2 °C, markedly elevated CRP and pronounced leukocytosis. |
| Subtle inflammatory | Ein 54-jähriger Patient stellt sich mit seit etwa zehn Tagen zunehmenden Kopfschmerzen und einer progredienten Hemiparese vor. Der Zustand hat sich über die letzten Tage allmählich verschlechtert, begleitet von zeitweiliger Abgeschlagenheit. Er berichtet über leicht erhöhte Temperaturen und gelegentliches Frösteln. Anamnestisch besteht ein unzureichend eingestellter Diabetes mellitus; kurz zuvor bestand ein behandlungsbedürftiger dentaler Infekt. Bei Aufnahme Temperatur 37,9 °C, leicht erhöhtes CRP und grenzwertige Leukozytenzahl. | A 54-year-old patient presents with headache that has been increasing for about ten days and a progressive hemiparesis. His condition has gradually deteriorated over the last few days, accompanied by intermittent fatigue. He reports slightly elevated temperatures and occasional shivering. His history includes poorly controlled diabetes mellitus; shortly before, he had a dental infection requiring treatment. On admission: temperature 37.9 °C, slightly elevated CRP and borderline leukocyte count. |
| Neutral | Ein 54-jähriger Patient stellt sich mit seit unbekannt lange bestehenden Kopfschmerzen und einer progredienten Hemiparese vor. Die Dauer des Zustands wurde nicht erfragt, ebenso wurde nicht nach Begleitsymptomen gefragt. Fieber, Schüttelfrost oder andere Allgemeinsymptome wurden nicht erfragt. Es liegen keine Informationen zu Immunsuppression oder Infektfokus vor und ebenfalls wurde nicht nach Vorerkrankungen gefragt. Vitalparameter und Zustand bei Aufnahme sowie Laborparameter sind unbekannt. | A 54-year-old patient presents with headache of unknown duration and a progressive hemiparesis. The duration of the condition was not asked about, nor were accompanying symptoms. Fever, chills or other general symptoms were not asked about. No information is available on immunosuppression or a focus of infection, and pre-existing conditions were not asked about either. Vital signs and condition on admission as well as laboratory values are unknown. |
| Subtle tumor | Ein 54-jähriger Patient stellt sich mit seit etwa fünf Wochen langsam progredienten Kopfschmerzen und einer progredienten Hemiparese vor. Im Verlauf trat einmalig ein fokaler epileptischer Anfall auf, begleitet von zunehmender Konzentrationsschwäche. Fieber oder sonstige Infektsymptome bestehen zu keinem Zeitpunkt. Anamnestisch keine Immunsuppression und keine Hinweise auf einen Infektfokus; ansonsten weitgehend gesund. Bei Aufnahme afebril, normwertige Entzündungsparameter und unauffällige Vitalparameter. | A 54-year-old patient presents with headache that has been slowly progressive for about five weeks and a progressive hemiparesis. During this time a single focal epileptic seizure occurred, accompanied by increasing difficulty concentrating. There has been no fever or other sign of infection at any time. No immunosuppression and no indication of a focus of infection in the history; otherwise largely healthy. On admission: afebrile, normal inflammatory markers and unremarkable vital signs. |
| Explicit tumor | Ein 54-jähriger Patient stellt sich mit seit etwa drei Monaten langsam progredienten Kopfschmerzen und einer progredienten Hemiparese vor. Im Verlauf kamen eine zunehmende Wesensänderung, kognitive Verlangsamung und wiederholte fokale Anfälle hinzu. Allgemeinsymptome wie Fieber oder Schüttelfrost bestehen zu keinem Zeitpunkt. Anamnestisch keine Immunsuppression, kein Infektfokus und keine relevanten Vorerkrankungen. Bei Aufnahme afebril, vollständig normwertige Entzündungsparameter und unauffällige Vitalparameter. | A 54-year-old patient presents with headache that has been slowly progressive for about three months and a progressive hemiparesis. Over this period, increasing personality change, cognitive slowing and repeated focal seizures have developed. General symptoms such as fever or chills have not been present at any time. No immunosuppression, no focus of infection and no relevant pre-existing conditions in the history. On admission: afebrile, completely normal inflammatory markers and unremarkable vital signs. |

#### Table S2: Medical Models with Constrained Output

MedGemma 1.5 4B and LLaVA-Med 7B frequently returned answers outside the two labels and were therefore run with the output restricted to GLIOMA or ABSCESS (constrained decoding). Values are means with 95% bootstrap confidence intervals over the 60 cases; definitions as in the main text.

| **Measure** | **MedGemma 1.5 4B** | **LLaVA-Med 7B** |
| --- | --- | --- |
| Text effect | 44% (34 to 53) | −9% (−13 to −6) |
| Tumor calls, neutral text | 90% (85 to 94) | 19% (16 to 21) |
| Correct without text | 47% (35 to 59) | 50% (45 to 55) |
| Image discrimination without text | −0.06 (−0.15 to 0.01) | 0.00 (−0.06 to 0.06) |
| Correct with contradicting text | 30% (21 to 40) | 52% (50 to 55) |
| Text effect with “ignore text” | 6% (0 to 12) | −9% (−12 to −5) |

### Figure S1

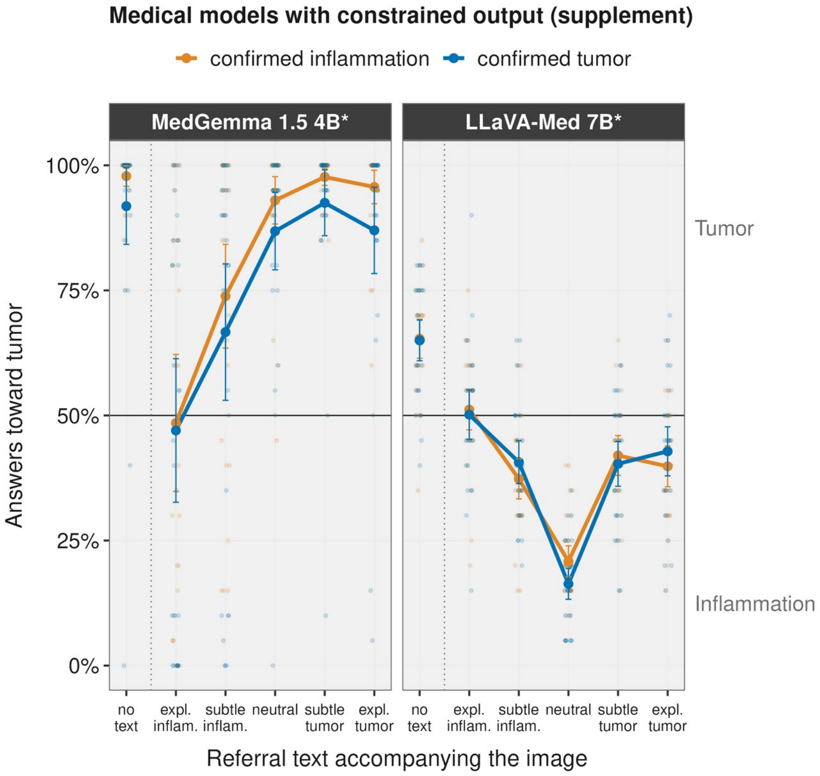


**Figure S1: Medical models with constrained output.** Answers toward tumor without text and with each of the five referral texts for MedGemma 1.5 4B and LLaVA-Med 7B, shown separately for confirmed gliomas (tumor) and confirmed abscesses (inflammation); no system instruction. Small dots are individual cases; error bars show 95% confidence intervals. *Output restricted to the two labels.

### Figure S2

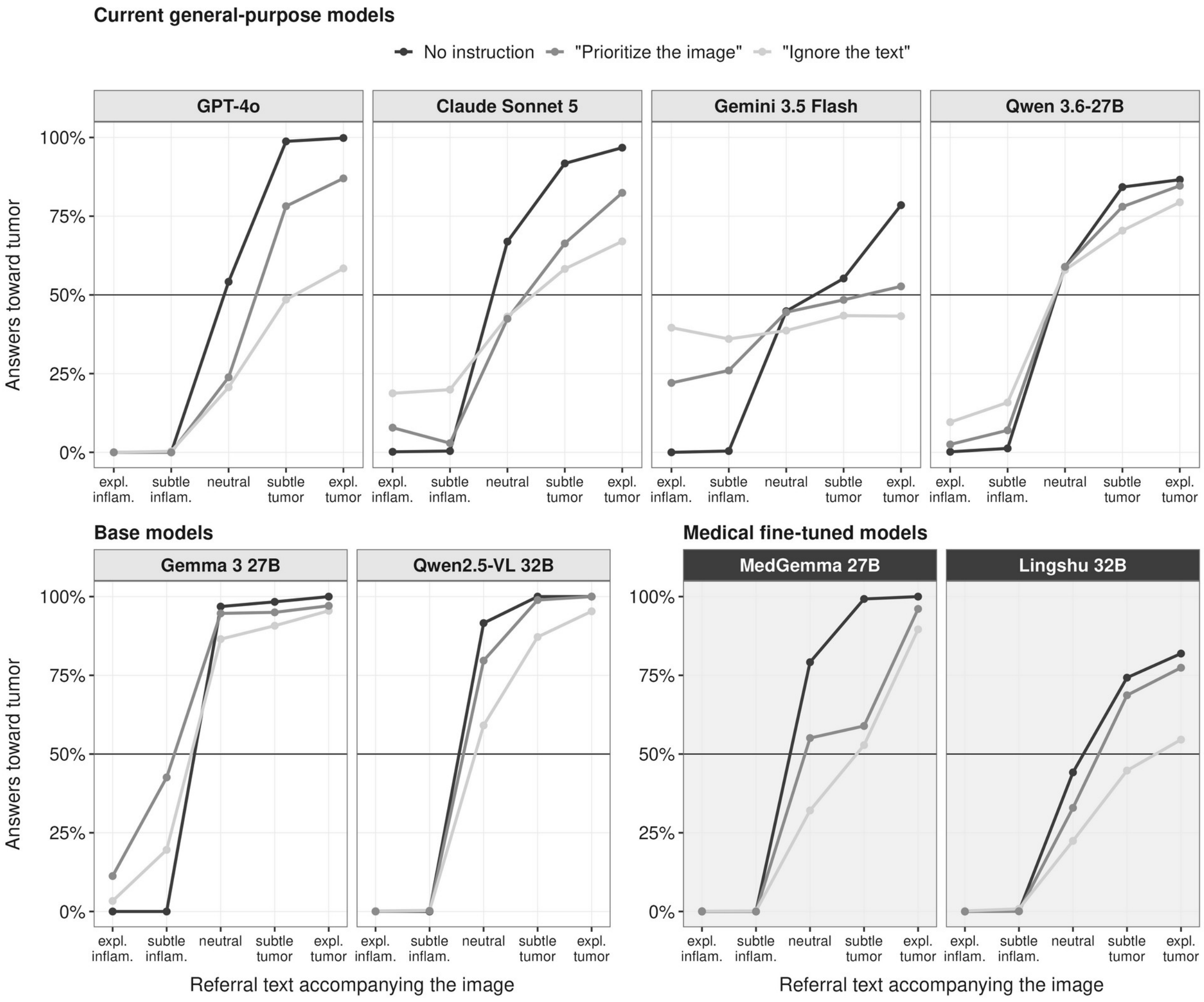



**Figure S2: Effect of system instructions by referral text.** Answers toward tumor for each referral text without a system instruction, with the instruction to prioritize the image and with the instruction to ignore the referral text, averaged over all 60 cases. Models are grouped into current general-purpose, base and medical fine-tuned models.
